# Time-Concordant Genomic and Wearable Phenotyping of Current Glycemic Status

**DOI:** 10.64898/2026.12.13.26370172

**Authors:** Sungjoo Han, Jaehong Kim, Anna Susanto, Moonseong Jeong, Timothy S. Chang

## Abstract

Hemoglobin A1c (HbA1c) reflects average glycemia over the preceding 2–3 months, shaped by clinical, behavioral, and physiological factors. Polygenic scores (PGS) quantify lifelong genetic susceptibility, whereas wearable-derived phenotypes may capture proximal behavioral and physiological context. We developed a time-concordant genomic–wearable–clinical phenotyping analysis to examine how genetic and wearable-derived phenotypes relate to current glycemic status. We analyzed 2,778 *All of Us* participants with PGS, Fitbit data, and HbA1c measurements. We extracted activity, sleep, and resting heart rate (RHR) from a 90-day Fitbit window paired with an HbA1c measurement taken within 90 days of the window midpoint. Both the PGS (*r* = 0.07) and wearable phenotypes (steps *r* = *−*0.17, sleep *r* = *−*0.16, RHR *r* = 0.22; all *P <* 0.001) were associated with current glycemic status, while PGS–wearable interactions were not significant. Among participants in the top PGS quartile, diabetes-range HbA1c was associated with shorter sleep (OR = 0.64) and higher RHR (OR = 1.97). Among 1,830 participants with normal-range or diabetes-range HbA1c, logistic regression with wearable features alone achieved a mean AUROC of 0.71 in five-fold cross-validation. Adding wearable features to the model with demographic variables and the PGS increased mean AUROC from 0.74 to 0.80. These findings suggest that time-aligned wearable phenotypes capture behavioral and physiologic correlates of current glycemic status that complement inherited susceptibility.

## I. Introduction

Type 2 diabetes (T2D) is a highly prevalent metabolic disease characterized by insulin resistance and impaired insulin secretion [1]. Accurate characterization of glycemic status is essential for identifying metabolic risk and guiding T2D prevention and management [2]. Hemoglobin A1c (HbA1c) is the standard measure of recent glycemic burden, reflecting average glucose over the preceding 2–3 months [3]. However, it requires a blood draw and laboratory access, which limits continuous or opportunistic monitoring. Prior work has therefore sought to characterize current glycemic status, or predict future diabetes onset, using genetic risk and, more recently, wearable signals [4]–[6]. Still, characterization from any single data source is limited due to HbA1c levels reflecting inherited susceptibility, behavior, physiology, and treatment [7].

Large-scale genome-wide association studies have enabled T2D polygenic scores (PGS) that aggregate common risk variants to estimate inherited susceptibility [8], [9]. T2D PGS can improve risk prediction beyond family history [10], [11], but their added value is often modest alongside established clinical and demographic factors [12], [13]. PGS performance also varies across patient subgroups defined by age, sex, and hypertension, so individuals at similar genetic risk can differ in glycemic status [13]. Thus, while a PGS characterizes long-term T2D risk [5], it may provide limited information about current HbA1c-based glycemic status, which is also shaped by behavior, physiology, and treatment [14], [15].

Wearable sensors provide continuous, objective measures of daily behavioral and physiological signals and may complement genetic risk for metabolic phenotyping [16], [17]. Heart rate, sleep duration, and step count have been linked to glycemic control and insulin resistance [6], [18], [19]. Most studies have examined wearable signals without genetic context [6], or have focused on longitudinal prediction of incident diabetes rather than current glycemic status [5].

It therefore remains unclear how T2D PGS and wearable phenotypes jointly relate to current glycemic status and whether they interact. Because individuals at similar genetic risk can differ in glycemic status, it is also unknown whether wearable phenotypes distinguish normoglycemia from dysglycemia among those at high genetic risk, independent of glucose-lowering treatment. Although wearable activity and genetic risk have been studied for incident T2D prediction, their relative contribution to classifying current HbA1c-defined glycemic status remains unclear.

In this study, we developed a time-concordant genomic–wearable–clinical phenotyping analysis to examine how genetic and wearable-derived phenotypes relate to current glycemic status (Fig. 1). We analyzed 2,778 *All of Us* Research Program participants with T2D PGS, Fitbit data, and HbA1c measurements. We (i) paired 90-day Fitbit-derived activity, sleep, and resting heart rate features with a temporally proximate HbA1c measurement; (ii) evaluated associations and interactions among the PGS, wearable-derived phenotypes, and current glycemic status; (iii) examined whether wearable phenotypes differed between normoglycemic and diabetic participants among those at high genetic risk, stratified by medication use; and (iv) assessed glycemic status classification using demographic, genetic, wearable, and combined feature sets.

**Fig. 1.**
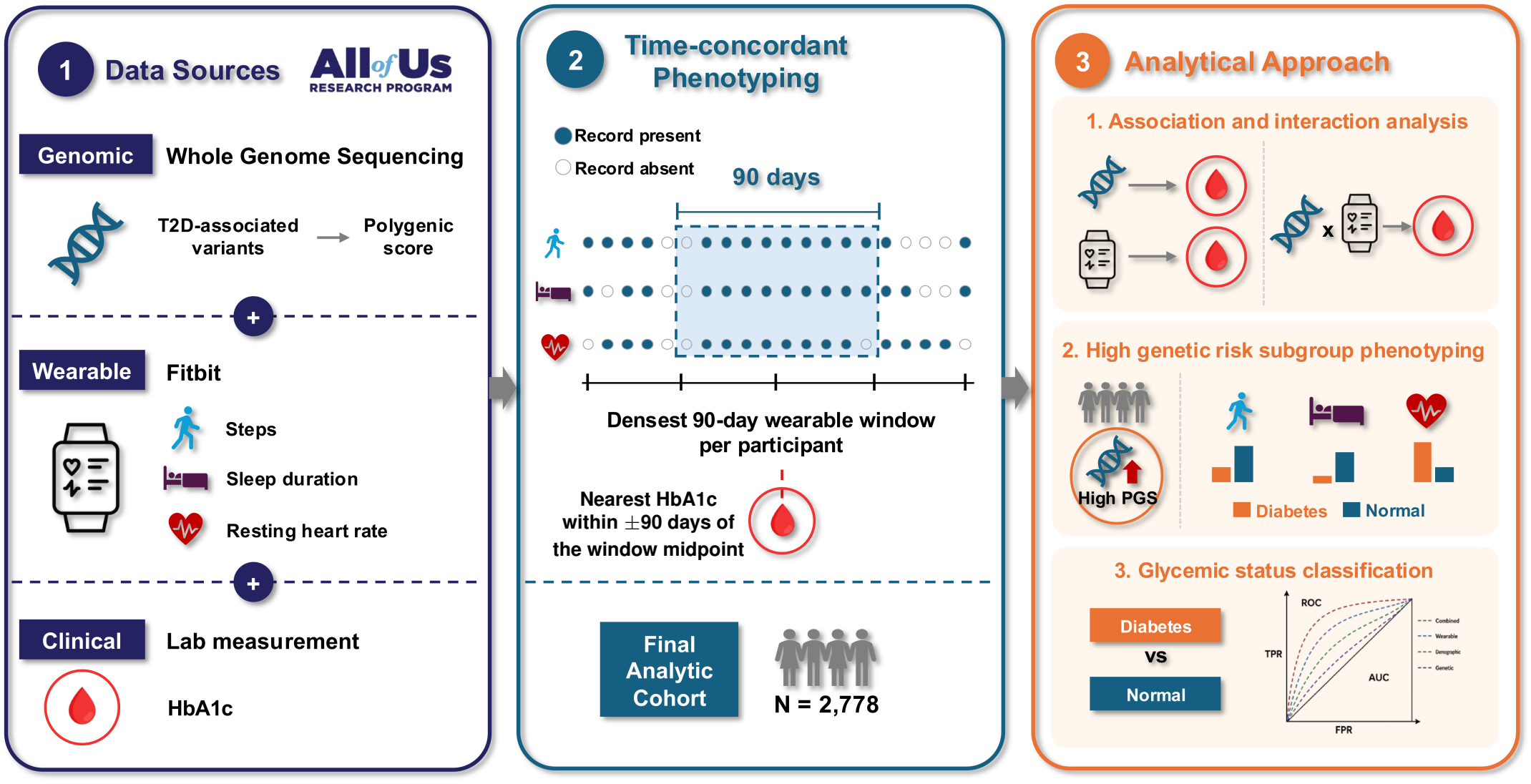
Overview of the study design.

## II. Methods

### A. Data Source and Wearable Feature Extraction

We used the *All of Us* Research Program Controlled Tier (CDR v8), which links whole-genome sequencing (WGS), longitudinal Fitbit data, electronic health record (EHR)-derived measurements, and demographic information [20]. Fitbit records included daily activity summaries, daily sleep summaries, and minute-level heart-rate data.

From the three domains captured by Fitbit (activity, sleep, and heart rate), we extracted a single representative feature per domain based on lowest missing rate and prior evidence linking each feature to diabetes-related metabolic outcomes [6], [18]. This reflects a trade-off between feature richness and sample size: requiring completeness across a larger number of features sharply reduces the number of participants with fully observed data.

- **Activity:** mean daily step count from the activity summary table, using valid step records within 100–45,000 steps/day.
- **Sleep:** mean duration of sleep at night measured as minutes asleep from the Fitbit daily sleep summary; main-sleep records within 120–900 minutes.
- **Resting heart rate (RHR):** estimated as the daily 5th percentile of minute-level heart rate values within 30–220 bpm and averaged across days.

### B. HbA1c Phenotype Definition

HbA1c measurements were identified from the EHR measurement table using LOINC codes (4548-4, 17856-6, 4549-2), with values restricted to 3–20% [21]. For each participant, we selected the HbA1c measurement closest to the midpoint of the 90-day Fitbit window, among measurements obtained within 90 days before or after that midpoint. Glycemic status was categorized using standard clinical thresholds: normal (*<* 5.7%), prediabetes (5.7%–6.4%), and diabetes (≥ 6.5%).

### C. Time-Concordant Cohort Construction

Among the 58,785 participants in the initial cohort, we identified each participant’s 90-day window with the greatest number of valid step days, using step data as the primary indicator of device wear. We excluded 11,112 participants who did not have a window with at least 60 valid step days, leaving 47,673. Within the selected window, we required at least one valid sleep day and at least one valid heart-rate day. These criteria excluded 12,553 participants (3,596 for sleep and 8,957 for heart rate), leaving 35,120. Of these, 3,542 met the HbA1c matching criterion. After excluding 182 participants with type 1 diabetes, 3,360 remained. Restricting the cohort to participants with complete data on sex, body mass index, whole-genome sequencing, and the first 10 ancestry principal components yielded a final analytic cohort of 2,778 participants.

### D. Medication Use

We identified glucose-lowering medication use from the drug exposure table by mapping drug concepts through the OMOP concept-ancestor hierarchy [22] to 17 agents from seven classes: biguanides, insulin, sulfonylureas, DPP-4 inhibitors, SGLT2 inhibitors, GLP-1 receptor agonists, and thiazolidinediones. Participants with ≥1 such exposure were classified as medication users.

### E. Polygenic Score Calculation

We computed a T2D polygenic score (PGS) using the published PGS000014 weights from the PGS Catalog [8], [23], comprising approximately 6.9 million variants harmonized to GRCh38. The score was applied to the *All of Us* ACAF-threshold WGS callset as a weighted sum of effect-allele dosages. Variants were matched by genomic position and allele, yielding approximately 3.47 million matched variants on average, with unmatched variants excluded without imputation. Scores were then standardized to zero mean and unit variance across the full cohort, without ancestry-specific standardization; ancestry principal components entered only the regression models (Section II-F).

### F. Association and Interaction Analyses with HbA1c

We assessed associations with HbA1c using Pearson correlation and linear regression. For regression, we standardized the PGS and wearable features, so each coefficient denotes the change in HbA1c per standard-deviation increase. Regression models adjusted for **C**_*i*_: age, age^2^, sex, age × sex, BMI, population-stratification principal components (PC1–PC10), hypertension, and cardiovascular disease (CVD; ischemic heart disease, heart failure, cerebrovascular disease, or arrhythmia). We identified hypertension and CVD from condition records dated on or before the end of the wearable window using the OMOP concept-ancestor hierarchy. To assess robustness to pharmacologic glucose lowering, medication-adjusted models additionally included Med_*i*_, a binary indicator of glucose-lowering medication use (Section II-D).

#### PGS–HbA1c association

We estimated the main effect of the PGS, where *β*_1_ is the association of interest.

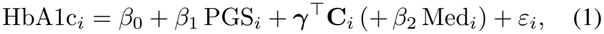

#### Wearable–HbA1c association

We estimated the main effect of each wearable feature *W* ∈ {steps, sleep, RHR}, with *β*_1_ quantifying the wearable–HbA1c association.

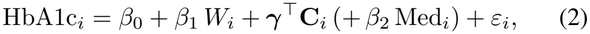

#### PGS × wearable interaction

We tested whether the association between each wearable feature and HbA1c varied by PGS by including an interaction term in the linear regression model.

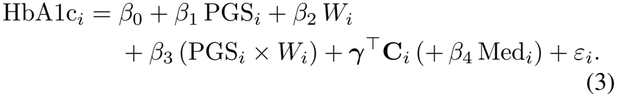

### G. Wearable Phenotypes Among Individuals at High Genetic Risk

To examine wearable phenotypes among individuals at high genetic risk, we restricted analysis to the top PGS quartile and assessed the association between each wearable feature and glycemic status (normal vs. diabetes) by logistic regression. We report odds ratios per standard-deviation increase. To limit overfitting in this smaller subgroup, models were adjusted only for age, sex, and BMI, and the overall model additionally included medication use. We fit separate models in medication-free and medication-treated participants. Given the small number of participants with diabetes in the medication-free stratum, the medication-stratified analyses were considered exploratory.

### H. Glycemic Status Classification

We performed participant-level binary classification (normal vs. diabetes-range HbA1c; prediabetes excluded), summarizing longitudinal Fitbit data into one feature vector and outcome label per participant over the 90-day window. The complete-case cohort included PGS, mean daily steps, mean sleep duration, resting heart rate, age, sex, and BMI.

We evaluated six feature sets (demographics; PGS only; wearable features only; demographics+PGS; demographics+wearable; demographics+PGS+wearable) across four classifiers (logistic regression, random forest, gradient boosting, and XGBoost), using five-fold stratified participant-level cross-validation and reporting the mean AUROC and mean average precision across folds. The incremental contribution of each domain was assessed by comparing the full model to the corresponding reduced model that omitted it (demographics+PGS for wearables; demographics+wearable for PGS).

### I. Statistical Analysis

Group differences in participant characteristics (Table I) were assessed using one-way ANOVA for continuous variables and chi-square tests for categorical variables. Pairwise differences in PGS and wearable phenotypes across glycemic status groups (Figs. 2 and 3) were evaluated using Mann–Whitney *U* tests. Statistical significance was defined as *P <* 0.05, with *P* values adjusted within each analysis family using the Benjamini–Hochberg (BH) procedure (Tables II and III). To quantify medication-related attenuation, we compared unadjusted and medication-adjusted coefficients using 2,000 bootstrap replicates. All analyses were conducted in Python using `statsmodels` and `scikit-learn`.

**TABLE I.** Participant Characteristics BY Glycemic Status.

| Characteristic | Normal<br>(n=1,327) | Prediabetes<br>(n=948) | Diabetes<br>(n=503) |
|---|---|---|---|
| *Demographics* |  |  |  |
| Age, years | 54.20 (15.52) | 61.62 (12.49) | 60.74 (12.66) |
| Female, % | 64.1 | 57.0 | 50.7 |
| BMI, kg/m<sup>2</sup> | 30.64 (7.28) | 32.21 (7.07) | 34.78 (7.69) |
| *Genetic ancestry, %* |  |  |  |
| European | 74.9 | 67.8 | 72.6 |
| African | 9.4 | 16.8 | 13.1 |
| Admixed American | 10.7 | 8.3 | 9.9 |
| Other | 4.9 | 7.1 | 4.4 |
| *Clinical* |  |  |  |
| HbA1c, % | 5.28 (0.27) | 5.97 (0.22) | 7.64 (1.40) |
| Glucose-lowering med., % | 20.4 | 39.5 | 86.9 |
| Hypertension, % | 45.7 | 67.3 | 82.7 |
| Cardiovascular disease, % | 31.3 | 38.3 | 39.2 |
| *Genomic* |  |  |  |
| T2D PGS (z-score) | −0.12 (0.92) | 0.14 (1.08) | 0.04 (1.01) |
| *Wearable (90-day window)* |  |  |  |
| Daily steps | 7,149 (3,705) | 6,330 (3,305) | 5,366 (3,160) |
| Sleep duration, min | 384.1 (68.0) | 370.2 (71.8) | 353.7 (75.8) |
| RHR, bpm | 61.8 (8.9) | 62.0 (9.0) | 66.9 (9.8) |

Values are mean (SD) or %.

**TABLE II.** Associations WITH HbA1C: PGS, Wearable Features, AND Their Interaction.

|  | Med.-unadjusted<br>*β* [95% CI] | Med.-adjusted<br>*β* [95% CI] |
|---|---|---|
| *Individual associations* |  |  |
| T2D PGS | 0.27 [0.16, 0.39]* | 0.16 [0.05, 0.27]* |
| Activity (steps) | −0.13 [−0.17, −0.09]* | −0.10 [−0.14, −0.06]* |
| Sleep (min) | −0.10 [−0.14, −0.07]* | −0.09 [−0.13, −0.06]* |
| RHR (bpm) | 0.26 [0.21, 0.30]* | 0.20 [0.16, 0.24]* |
| *PGS × wearable interaction* |  |  |
| PGS × activity | 0.02 [−0.02, 0.06] | 0.01 [−0.03, 0.04] |
| PGS × sleep | −0.02 [−0.06, 0.02] | −0.03 [−0.06, 0.01] |
| PGS × RHR | −0.01 [−0.04, 0.03] | 0.00 [−0.04, 0.04] |

*β* per SD (95% CI). Both models are covariate-adjusted; the medication-adjusted model additionally includes glucose-lowering medication. \*BH-FDR *q* < 0.05.

**TABLE III.** Wearable Associations With Diabetes Status Among Participants IN THE Top PGS Quartile, BY Medication Use.

|  | Overall<sup>†</sup><br>(N=412) | Medication-free<br>(N=230) | Medication-treated<br>(N=182) |
|---|---|---|---|
| Activity (steps) | 0.84 [0.63, 1.11] | 0.69 [0.42, 1.15] | 0.93 [0.64, 1.36] |
| Sleep (min) | 0.64 [0.48, 0.85]* | 0.59 [0.36, 0.94]* | 0.68 [0.47, 0.98] |
| RHR (bpm) | 1.97 [1.44, 2.70]* | 1.82 [1.09, 3.04]* | 2.32 [1.51, 3.57]* |

OR per SD (95% CI), adjusted for age, sex, and BMI. <sup>†</sup>Additionally adjusted for medication. \*BH-FDR *q* < 0.05; stratified analyses are exploratory.

**Fig. 2.**
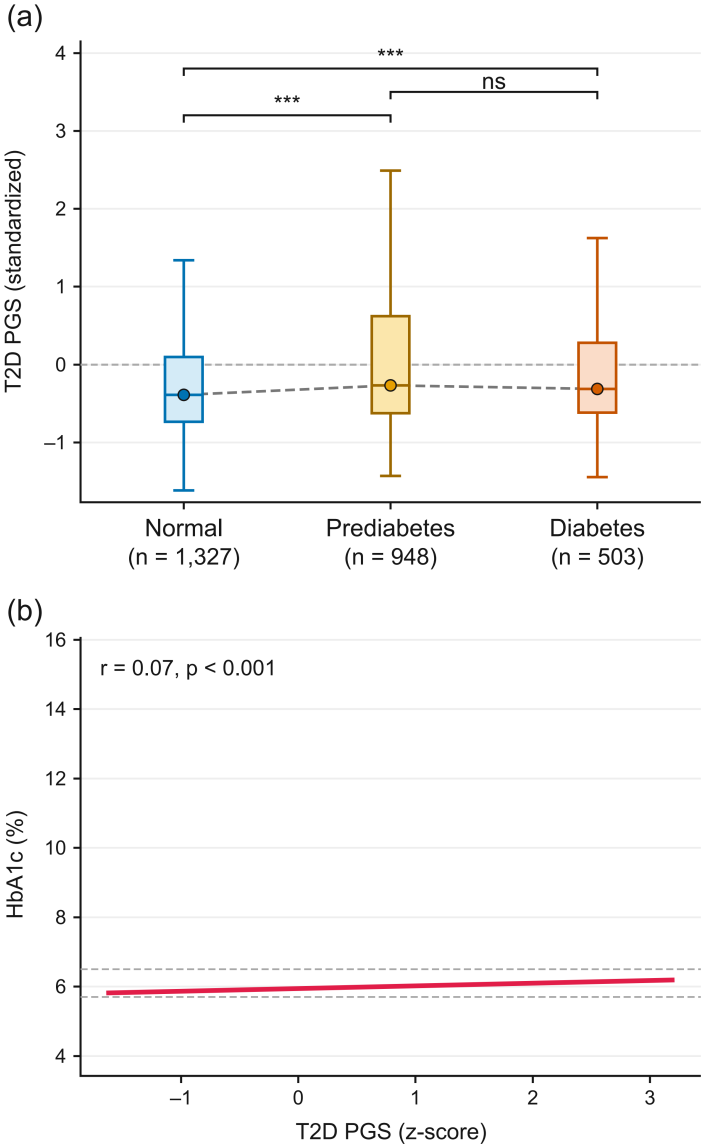
T2D polygenic score and glycemic status. (a) Standardized T2D PGS across glycemic status groups (colored dots indicate group medians, and the dashed line connects them). Pairwise comparisons by two-sided Mann–Whitney *U* test (^*\*\*\**^*P <* 0.001; ns, not significant). (b) Univariate associations between T2D PGS and HbA1c with a fitted linear regression line; dashed lines mark the 5.7% and 6.5% HbA1c thresholds.

**Fig. 3.**
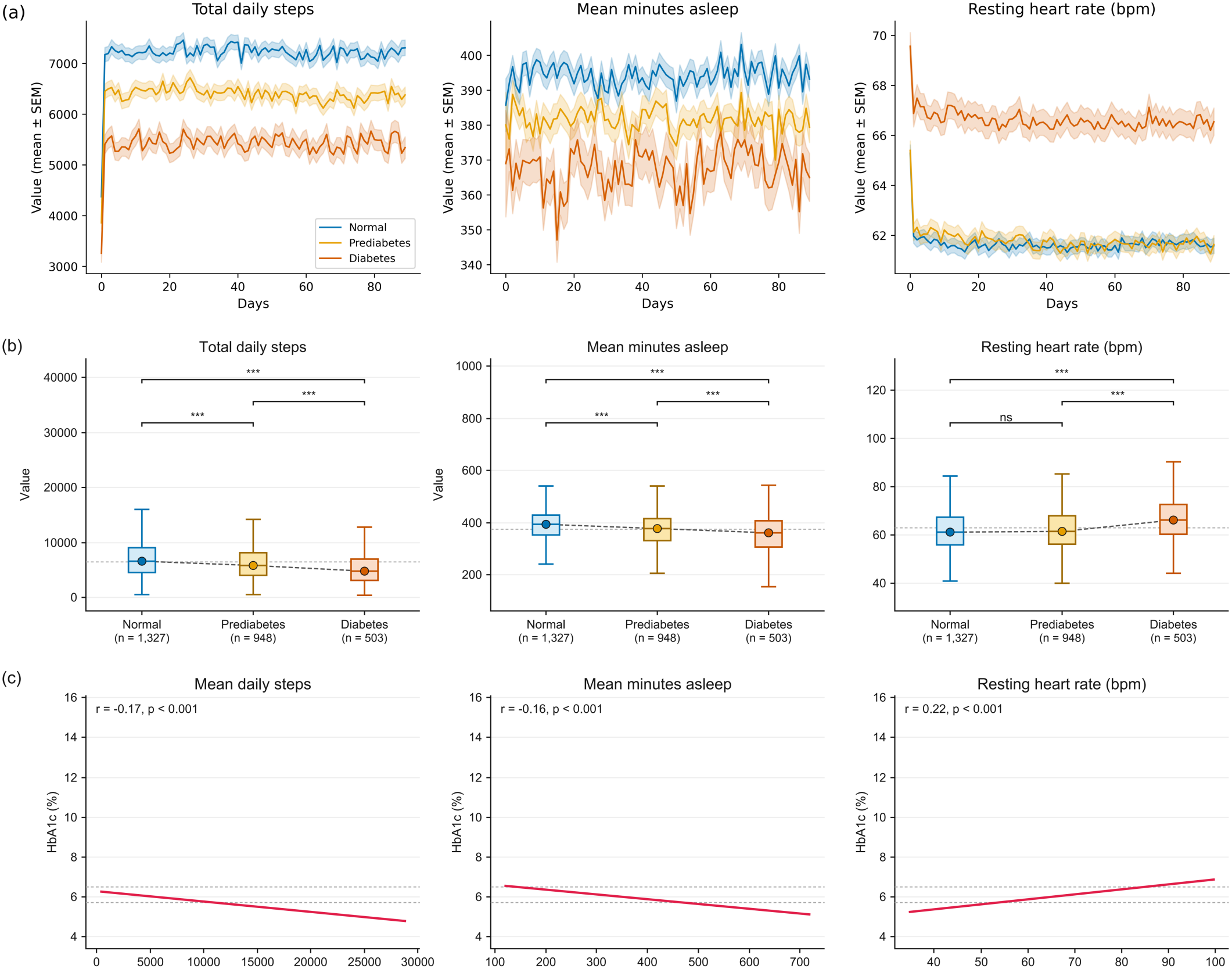
Wearable-derived phenotypes across HbA1c-based glycemic status. (a) Daily trajectories (mean *±* SEM) of sleep duration, steps, and resting heart rate over the 90-day window by group. (b) Colored dots indicate group medians, and the dashed line connects them. Pairwise comparisons from two-sided Mann–Whitney *U* tests (*** *P <* 0.001, ** *P <* 0.01, * *P <* 0.05; ns, not significant). (c) Univariate associations between each wearable feature and HbA1c (medication-unadjusted) with a fitted linear regression line; dashed lines mark the 5.7% and 6.5% thresholds.

## III. Results

### A. Cohort Characteristics and Time-Concordant Phenotypes

The final cohort comprised 2,778 participants (1,327 normal, 948 prediabetes, 503 diabetes; Table I). All characteristics other than HbA1c, which defined the groups, differed across groups (*P <* 0.01). The diabetes group was older, had higher BMI, and used glucose-lowering medication far more often than the normal group (86.9% vs. 20.4%). Hypertension and cardiovascular disease (CVD) were also more common in the diabetes group (82.7% and 39.2% vs. 45.7% and 31.3%).

The T2D PGS differed across glycemic status groups (Fig. 2a), being lowest in the normal group (−0.12) and elevated in both prediabetes (0.14) and diabetes (0.04), with no significant difference between the latter two. The PGS did not increase monotonically with glycemic severity. These group comparisons used the cohort-standardized PGS without ancestry adjustment, and ancestry composition differed across groups (Table I), so they can reflect ancestry-related differences in score distribution. The PGS was only weakly correlated with HbA1c across the cohort (*r* = 0.07, *P <* 0.001; Fig. 2b).

Wearable phenotypes also differed across glycemic status, as participants with diabetes took fewer daily steps, slept less, and had higher resting heart rate (RHR). These differences were stable across the 90-day window rather than driven by isolated days (Fig. 3a), and each feature correlated with HbA1c (steps *r* = −0.17, sleep *r* = −0.16, RHR *r* = 0.22; all *P <* 0.001; Fig. 3c). Prediabetes fell between normal and diabetes across features, except for RHR, where it resembled the normal group (Fig. 3b).

### B. Associations and Interactions with Glycemic Status

Both the PGS and all three wearable phenotypes were each associated with HbA1c (Table II). The PGS showed a positive association (*β* = 0.27), consistent with its established link to T2D risk. Among wearable phenotypes, higher RHR showed the strongest association (*β* = 0.26), followed by lower activity (*β* = −0.13) and shorter sleep (*β* = −0.10).

After adjusting for medication, the associations followed similar directions but were modestly attenuated. The PGS attenuation was significant and exceeded that of the wearable features (bootstrap Δ*β* = 0.115 vs. ≤ 0.059), consistent with greater dependence of the PGS association on treatment.

None of the PGS×wearable interaction terms reached significance in the unadjusted or medication-adjusted models (all *P >* 0.1; Table II). All interaction estimates had confidence intervals that included zero.

### C. Wearable Phenotype Differences Among Genetically High-Risk Participants

Among genetically high-risk participants (top PGS quartile), shorter sleep (OR 0.64 per SD [95% CI, 0.48–0.85]) and higher RHR (OR 1.97 [1.44–2.70]) were associated with diabetes, whereas activity was not significant (Table III, Fig. 4).

**Fig. 4.**
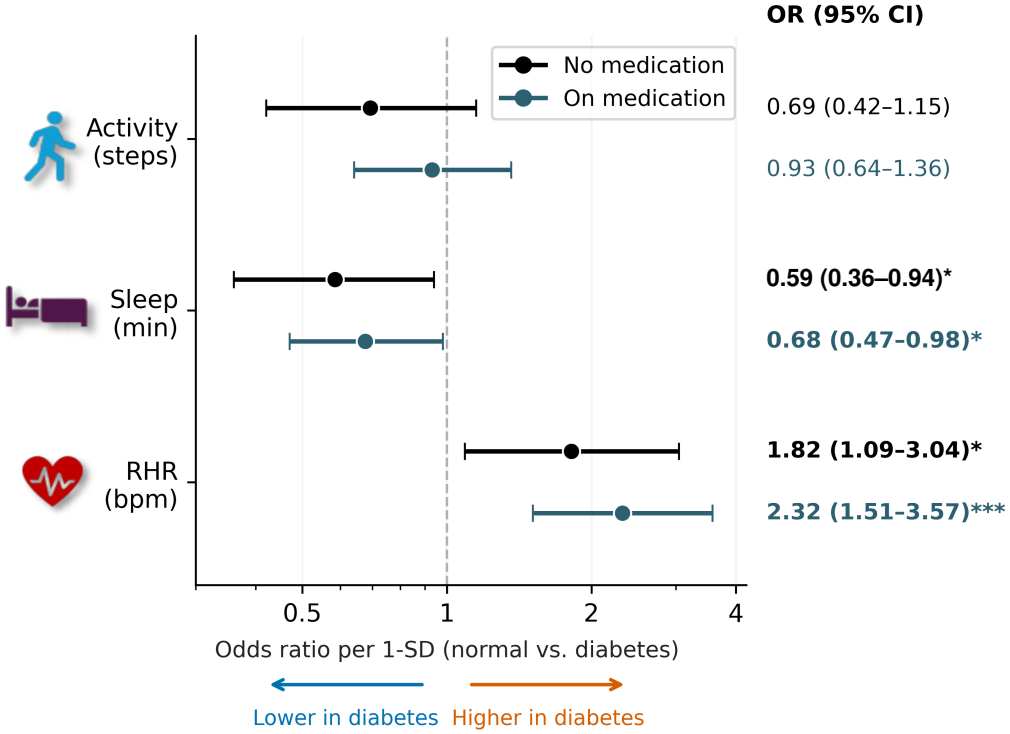
Wearable associations with diabetes status among high-PGS participants (top 25%), stratified by medication use. Odds ratios (per 1-SD, 95% CI) from logistic regression (normal vs. diabetes), adjusted for age, sex, and BMI. Asterisks denote nominal ^*\**^*P <* 0.05 and ^*\*\*\**^*P <* 0.001; Table III reports BH-FDR significance.

Stratifying by medication use, RHR remained associated in both medication-free (OR 1.82) and treated (OR 2.32) participants. Sleep was significant in medication-free participants (OR 0.59) but not after correction in the treated group (OR 0.68).

### D. Glycemic Status Classification

We quantified the incremental contribution of each feature set to classifying normal versus diabetes (Table IV, Fig. 5). In logistic regression, the PGS-only model had an AUROC of 0.54, compared with 0.72 for demographics alone and 0.71 for wearable features alone. Across the four classifiers, adding the PGS increased AUROC by 0.01 to 0.02 over demographics alone and by 0.00 to 0.01 over demographics plus wearables. Adding wearable features to demographics increased AUROC by 0.06 to 0.08.

**TABLE IV.** Glycemic Status Classification BY Feature Set AND Model (D=503, N=1,327)

|  | AUROC / Average Precision |  |  |  |
| Feature set | LR | RF | GBM | XGB |
|---|---|---|---|---|
| Demo | 0.72 / 0.47 | 0.73 / 0.49 | 0.71 / 0.47 | 0.70 / 0.47 |
| PGS | 0.54 / 0.32 | 0.55 / 0.32 | 0.54 / 0.32 | 0.55 / 0.33 |
| Wearable | 0.71 / 0.48 | 0.71 / 0.48 | 0.68 / 0.44 | 0.68 / 0.45 |
| Demo + PGS | 0.74 / 0.48 | 0.74 / 0.48 | 0.72 / 0.48 | 0.71 / 0.46 |
| Demo + Wearable | 0.80 / 0.57 | 0.79 / 0.57 | 0.78 / 0.55 | 0.77 / 0.53 |
| Demo + PGS + Wearable | **0.80 / 0.57** | **0.79 / 0.58** | **0.78 / 0.55** | **0.78 / 0.54** |

Mean AUROC / AP from 5-fold person-level cross-validation (diabetes prevalence = 0.275). N, normal; D, diabetes; LR, logistic regression; RF, random forest; GBM, gradient boosting; XGB, XGBoost.

**Fig. 5.**
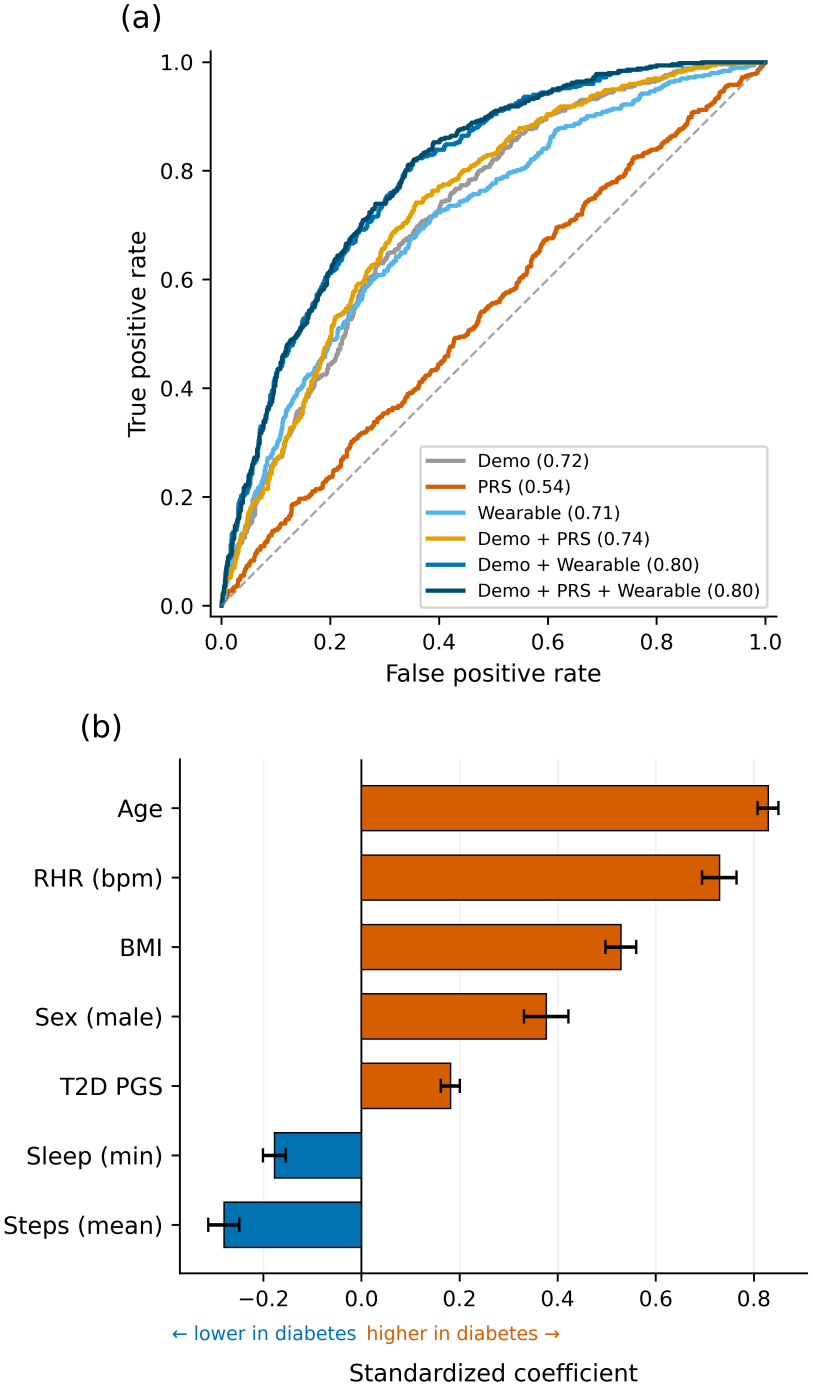
Logistic regression classification of normal-range versus diabetes-range HbA1c. (a) ROC curves for six feature sets. (b) Standardized logistic regression coefficients for the full model; positive values indicate higher odds in diabetes.

The logistic regression models with all features and with demographics plus wearable features both achieved a mean AUROC of 0.80 and a mean average precision of 0.57. Older age, higher RHR, higher BMI, and higher PGS were associated with higher odds of diabetes-range HbA1c, whereas longer sleep duration and more daily steps were associated with lower odds (Fig. 5b). When stratified by medication use (Table V), discrimination was generally lower in the medication-treated subgroup, most markedly for the PGS-only model (AUROC 0.56 to 0.45).

**TABLE V.** Logistic Regression Classification Stratified BY Medication Use.

|  | AUROC / Average Precision |  |
| Feature set | No med.<br>(D=66, N=1,056) | On med.<br>(D=437, N=271) |
|---|---|---|
| Demo | 0.70 / 0.18 | 0.66 / 0.73 |
| PGS | 0.56 / 0.11 | 0.45 / 0.59 |
| Wearable | 0.72 / 0.19 | 0.61 / 0.70 |
| Demo + PGS | 0.72 / 0.21 | 0.65 / 0.73 |
| Demo + Wearable | 0.78 / 0.26 | 0.72 / 0.79 |
| Demo + PGS + Wearable | **0.78 / 0.27** | **0.72 / 0.79** |

Mean AUROC / AP from 5-fold person-level cross-validation, stratified by glucose-lowering medication use. D, diabetes; N, normal. Baseline AP equals the diabetes prevalence in each stratum (0.06 and 0.62, respectively).

## IV. Discussion

Using a time-concordant analysis of 2,778 *All of Us* participants, we examined how PGS and wearable phenotypes relate to current HbA1c-based glycemic status. Wearable phenotypes showed stronger and more consistent associations than the PGS, with no significant PGS × wearable interaction, and improved classification beyond demographic and genetic predictors.

Because our target was current glycemic status rather than future T2D onset, the weak PGS–HbA1c association and limited incremental classification value were expected. PGS captures lifelong susceptibility rather than recent behavioral, physiologic, or treatment-related context. This pattern is consistent with He et al. [12], who reported a similarly weak PGS–HbA1c correlation in UK Biobank (*r* = 0.092 vs. *r* = 0.07 in our cohort) and found that a nongenetic lifestyle polyexposure score outperformed the PGS for incident T2D prediction. In contrast, a recent *All of Us* survival study found that adding PGS substantially improved incident-T2D prediction [5], supporting the greater utility of genetic susceptibility for long-term risk stratification than for characterizing current glycemic status.

Higher RHR, lower activity, and shorter sleep were associated with dysglycemic status, consistent with wearable studies linking these signals to insulin resistance [6], [18], [24], [25]. RHR was the strongest wearable correlate, matching prior reports that RHR is among the wearable features most correlated with insulin resistance and improves prediction when added to clinical factors [6], [19]. The PGS–HbA1c association was attenuated after medication adjustment (bootstrap Δ*β* = 0.115) [26], [27], more than the wearable associations (Δ*β* ≤ 0.059), suggesting that the PGS association partly reflects diagnosis and treatment context. In contrast, shorter sleep and higher RHR remained associated with diabetes among medication-free participants in the top PGS quartile. This study has limitations. The cross-sectional design precludes causal inference, and the medication-free diabetes group was small. The PGS was derived mainly from European-ancestry data [4], [13], [28], and PC adjustment does not ensure equivalent performance across ancestries; the HbA1c-specific PGS000130 [14] matched only 19 variants. Approximately half of the PGS000014 variants matched the callset. Outside the regression models, we used the cohort-standardized PGS without ancestry adjustment, so the group comparisons, the top-quartile definition, and the PGS classification features can reflect ancestry-related differences in score distribution. The 90-day summaries omit day-to-day and circadian variation, and, because we selected the window by wear density, the HbA1c measurement could fall before, within, or after it. We validated models only internally, without calibration or class-imbalance correction, as no external cohort, including UK Biobank, supported the time-concordant design. Future work should evaluate richer wearable features and prediabetes.

## V. Conclusion

By pairing a 90-day wearable window with a temporally proximate HbA1c measurement, we found that current glycemic status was more consistently associated with proximal behavioral and physiologic signals than with inherited susceptibility, and that wearable features improved classification while the PGS added little. Time-concordant wearable phenotyping thus offers an objective, non-invasive complement to genetic risk for characterizing current glycemic status.

## Declarations

### Ethics statement

This study used deidentified data from the *All of Us* Research Program Controlled Tier. The *All of Us* Institutional Review Board oversees the program, and all participants provided informed consent. No separate institutional review board approval was obtained for this secondary analysis.

### Data availability

This study used version 8 of the *All of Us* Controlled Tier Curated Data Repository. Authorized researchers can access these data through the All of Us Researcher Workbench.

## Acknowledgment

We gratefully acknowledge *All of Us* participants for their contributions. We also thank the National Institutes of Health’s *All of Us* Research Program for making available the participant data examined in this study.

